# MOCHA: open-source software for quantitative analysis of anterior segment optical coherence tomography

**DOI:** 10.64898/2026.12.10.26369468

**Authors:** Fabian Yii, Jeongmin Lee

## Abstract

**Purpose:** To introduce Multipurpose Ocular Characteristics and Health Analyser (MOCHA)—an open-source, standalone desktop application that offers end-to-end workflows for extracting quantitative features from anterior segment optical coherence tomography (AS-OCT) scans.

**Methods:** MOCHA automatically delineates anatomical boundaries and localises the scleral spur (SS) using deep learning (DL) and classical image processing pipelines, with interactive tools available for manual refinement when needed. It also supports refraction correction and an “ancillary” mode for ciliary muscle analysis. For use case testing, we batch-processed an external dataset to investigate the association between six pertinent MOCHA-extracted features and angle-closure glaucoma (ACG) using logistic regression.

**Results:** The DL models integrated within MOCHA achieved good performance on unseen data: mean Dice coefficients were 0.937-0.965 for corneoscleral segmentation and 0.900-0.957 for iris segmentation across three internal test sets, and SS localisation had a small mean error (Euclidean distance) of 18.1 pixels on an internal test set (2130 by 998 pixels). In the external dataset, 281 of 1106 B-scans had gonioscopically confirmed ACG. Consistent with previously reported associations, ACG odds increased with decreasing angle opening distance, trabecular-iris space area and anterior chamber depth, and with increasing lens vault, iris curvature and iris area. The areas under the receiver operating characteristic curves for these features were well above the random classification threshold.

**Conclusions:** MOCHA features a graphical user interface and can be easily deployed on Windows or macOS via a single installer (https://github.com/fyii200/MOCHA).

**Translational Relevance:** MOCHA reduces technical barriers for end users with limited programming experience and facilitates transparent, reproducible measurements in anterior segment research.

## Introduction

Anterior segment optical coherence tomography (AS-OCT) is a high-resolution imaging modality that allows *in vivo* assessment of the anterior eye, facilitating the diagnosis and management of various ocular diseases.^1,2^ One notable application of AS-OCT lies in the evaluation of anterior chamber features to diagnose angle-closure glaucoma (ACG), a sight-threatening disease characterised by elevated intraocular pressure arising from a narrow or closed iridocorneal angle.^2^ Because AS-OCT is rapid and requires no contact with the ocular surface, it is especially valuable when gonioscopy, the clinical reference standard for assessing the iridocorneal angle, is unfeasible due to such reasons as corneal pathology or poor patient cooperation.^2^ Researchers also use AS-OCT to investigate morphological changes in the ciliary muscle during accommodation and across refractive error subtypes, although imaging this structure requires participants to maintain eccentric fixation (non-primary gaze) during image acquisition.^3–8^

Quantitative AS-OCT analysis allows measurements to be made in an objective and repeatable manner.^9^ Previous studies have relied on manual annotation with built-in digital callipers^10–13^ or custom computer programs.^14–17^ While practical for small datasets, manual annotation becomes prohibitively laborious at scale. Notable computer programs suited for larger datasets that extract anterior chamber features (e.g. angle-opening distance) include the Zhongshan Angle Assessment Program^14,15^ and the Anterior Segment Analysis Program.^16,17^ However, both are closed-source, semi-automatic tools requiring manual localisation of the scleral spur. These programs also do not natively correct for optical distortions caused by refraction as light rays propagate through ocular media of varying refractive indices,^18^ thus requiring input images that have already been de-warped, either internally by the imaging system or externally via offline post-processing. Although several commercial AS-OCT devices now offer built-in tools for fully automatic analysis with refraction correction (e.g. Heidelberg ANTERION Metrics App), their proprietary, platform-dependent nature precludes the analysis of images from third-party devices. While existing tools developed for ciliary muscle analysis include both closed-source and open-source options, they remain limited by their exclusive focus on a single anatomical structure.^19,20^

Against this backdrop, we developed Multipurpose Ocular Characteristics and Health Analyser (MOCHA)—an open-source, standalone desktop application offering end-to-end workflows for extracting quantitative features from AS-OCT scans. These workflows are detailed in the following sections, but we provide a high-level overview here for ease of reference. Briefly, MOCHA loads all compatible files from a user-specified input directory and performs image pre-processing. It then automatically delineates anatomical boundaries and localises the scleral spur using deep learning (DL) and classical image processing pipelines, allowing manual refinement and raytracing-based refraction correction (when needed) before extracting imaging features. Two modes are currently offered: a fully automatic primary mode supporting batch processing and a semi-automatic “ancillary” ciliary muscle mode (Figure 1).

**Figure 1.**
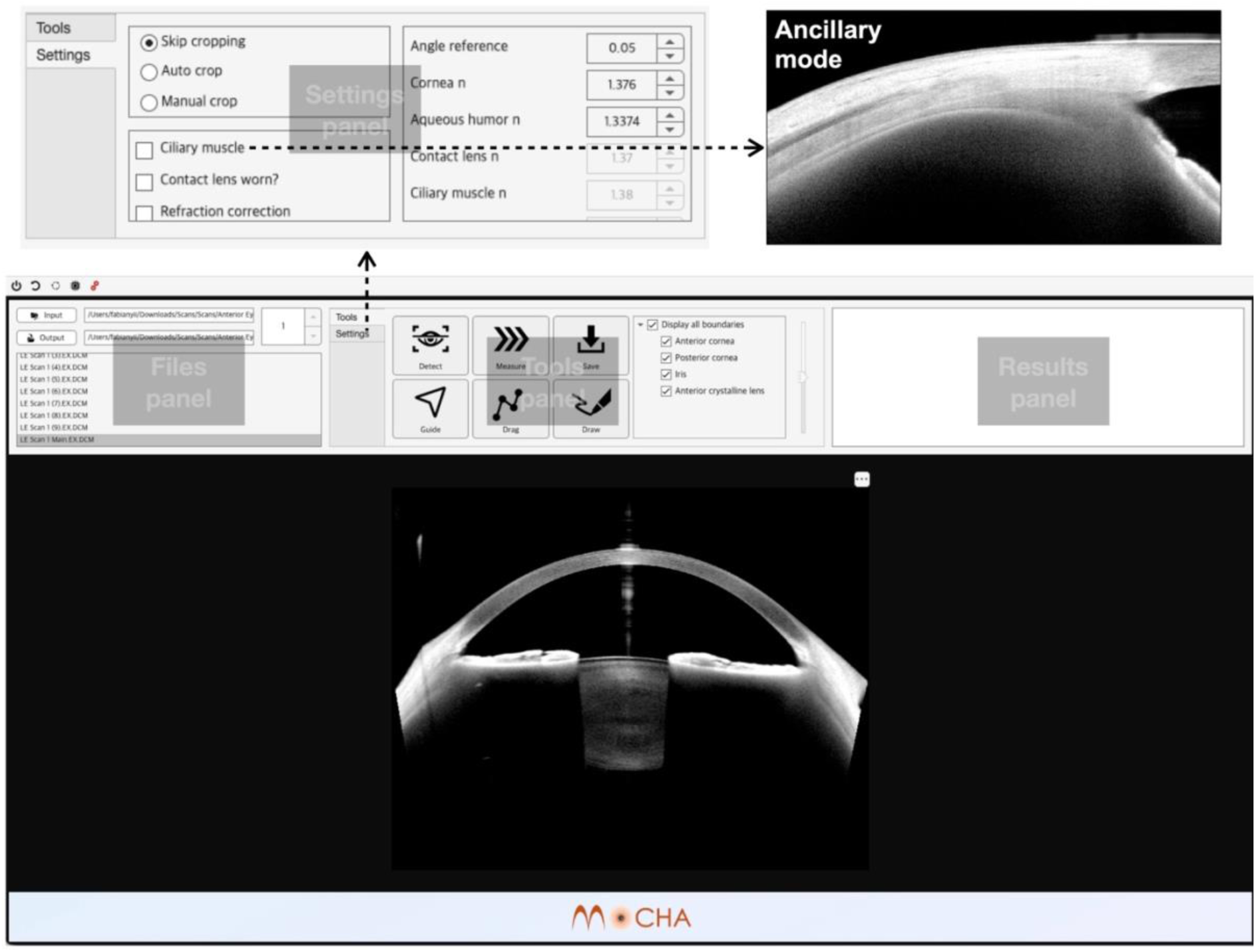
Key elements of MOCHA’s graphical user interface. Examples of expected inputs in the primary and ancillary (ciliary muscle) modes are shown in the main display area and the top inset, respectively. The files panel features buttons for selecting the input and output directories, a list box displaying loaded image files and a numeric spinner for selecting the B-scan slice number (for stacked B-scans). The settings panel contains radio buttons for selecting the crop option; checkboxes for enabling ancillary (ciliary muscle) mode, indicating the presence of a contact lens (Supplementary S3) and enabling refraction correction; and numeric spinners for adjusting refractive indices. The tools panel contains the main analysis buttons, including “Detect” (automatic delineation of anatomical boundaries, scleral spur localisation and curve fitting), manual refinement tools (“Guide”, “Drag” and “Draw”), “Measure” (for extracting features) and “Save” (for saving results locally). The results panel displays the extracted features after clicking “Measure”.

## Methods

MOCHA’s codebase was written in MATLAB R2026a, with its graphical user interface (GUI) built using MATLAB App Designer. The software underwent continual development from 2025 to 2026 through an iterative cycle of implementation (FY) and user testing (JL). A single .exe (for Windows) or .app (for macOS) installer handles all dependencies, including the free MATLAB Runtime and DL models, making local deployment of MOCHA a straightforward, code-free process. The DL models (detailed later) were implemented in PyTorch (Python 3.14.6) and imported into MATLAB via the Open Neural Network Exchange format. While PNG and JPEG formats are supported, the preferred input format is DICOM because its embedded pixel spacing metadata (mm/pixel) enable measurements in physical units rather than pixels.

Table 1 summarises all five publicly available datasets used in this work. Three datasets (further information is provided in Supplementary S1) were used to develop a DL model for corneoscleral and iris segmentation.^21–23^ Collectively, 4089 B-scans from 398 individuals were included from these datasets. We randomly split these datasets into training (80%), validation (10%) and test (10%) sets at both the dataset and individual levels to avoid data leakage. A fourth dataset comprising 4800 B-scans from 199 individuals was used to develop another DL model for scleral spur localisation.^24^ Of these B-scans, 960 had confirmed gonioscopic signs of angle closure. Following the train/validation/test split originally prescribed by the data provider,^24^ 1600 B-scans were included in each set. A fifth dataset^25^ was used as an external test set for both iris segmentation and scleral spur localisation, as well as for the use case testing described in the Software Summary section. This dataset contained 1106 B-scans from 627 individuals, including 281 B-scans with confirmed ACG based on established clinical criteria using gonioscopy to assess the iridocorneal angle.^25^

**Table 1.** Summary of datasets used in the present work.

| Name | Dimensions, pixels | Device manufacturer | Mean (SD) age, years | Train, Val, Test* | Use |
|---|---|---|---|---|---|
| MCOA<sup>21</sup> | 3900 X 2500 | TowadPI Medical Technology (Beijing, China) | 47.2 (15.4)<br>3 to 90 | 312, 38, 42 | Corneoscleral and iris segmentation |
| AIDK<sup>22</sup> | 1657 X 1000; 1723 X 1000 | Tomey Corporation (Nagoya, Japan) | 54.6 (19.3)<br>4 to 92 | 1053, 68, 47 | Corneoscleral and iris segmentation |
| META<sup>23</sup> | 3328 X 400 | Reality Labs, Meta (US) | 39.5 (11.3)<br>20 to 69 | 1872, 317, 340 | Corneoscleral and iris segmentation |
| AGE<sup>24</sup> | 2130 X 998 | Tomey Corporation (Nagoya, Japan) | 47.2 (15.4) | 1600, 1600, 1600 | Scleral spur localisation |
| MSDC<sup>25</sup> | 2035 X 1868 | Tomey Corporation (Nagoya, Japan) | Not reported | 1106 (external dataset) | Scleral spur localisation; iris segmentation; Use case testing |

*\*Number of B-scans in the train, validation and test sets*

### Image Pre-processing

Input B-scans for each DL model were Z-score normalised using the mean and standard deviation of pixel intensities in the training set, before resizing them to 256 Χ 256 pixels. With the exception of B-scans from the META dataset, which were cropped to approximately 700 Χ 300 pixels to remove large empty space, cropping was not required for other datasets. During deployment, the software applies these same pre-processing steps and allows the user to automatically crop (Figure 2), manually crop or skip cropping (default) the input B-scan via the GUI.

**Figure 2.**
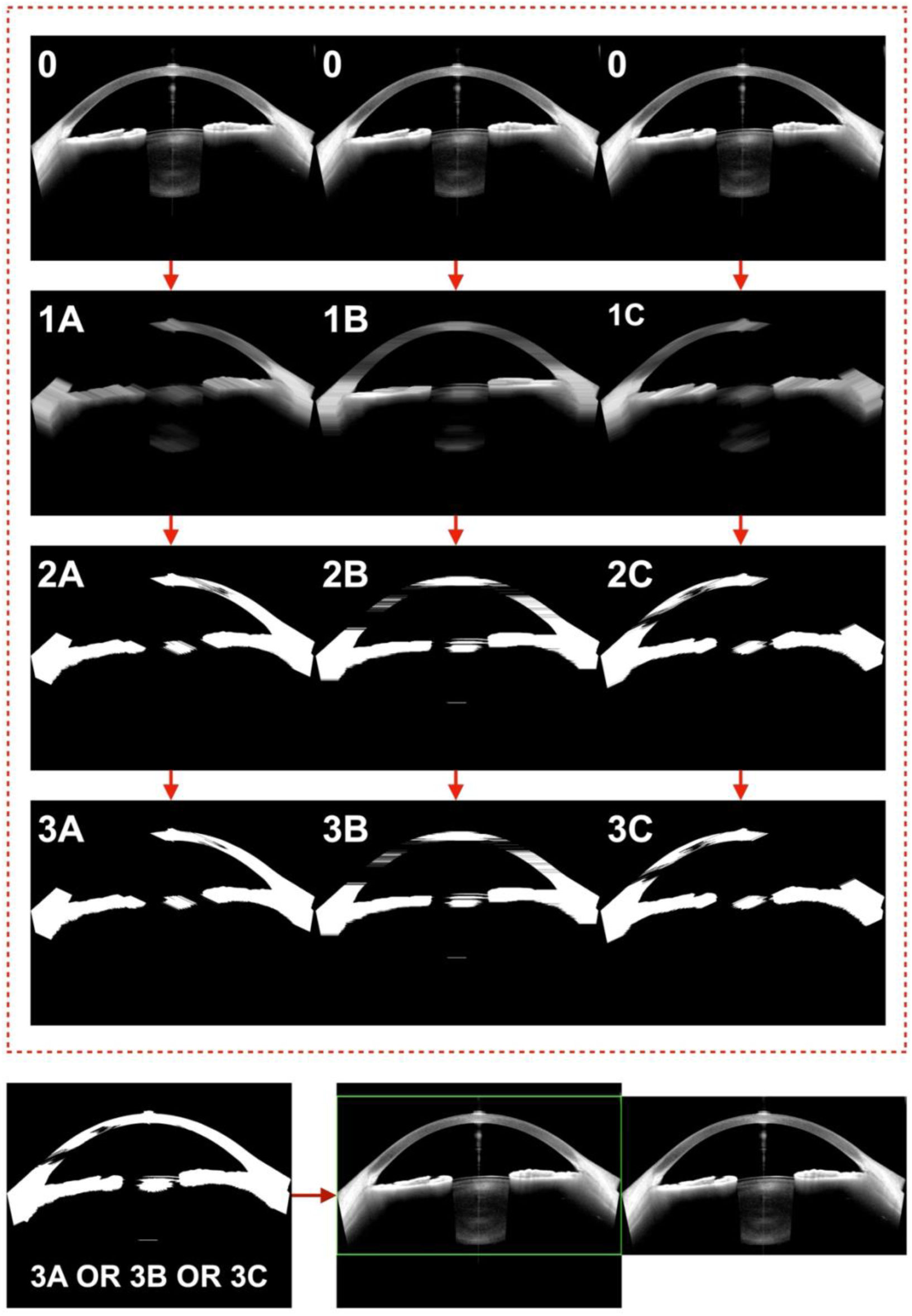
To automatically crop an image (0 denotes the original image), MOCHA first applies morphological opening using a rotating line structuring element at -25° (1A), 0° (1B) and 25° (1C) to isolate the main anatomical features while removing background noise. Each opened B-scan is then binarised using the Otsu’s method (2A-C), followed by a flood-fill operation (3A-C) to close small gaps. Finally, the resulting masks are combined via a bitwise *OR* operation, and a bounding box around non-zero pixels (with a 5% padding buffer and a minimum of 10 pixels) is used to crop the original image.

### Anatomical Boundaries

A U-Net with an EfficientNet-B3 encoder (hereafter referred to as ASnet) was trained to segment the corneosclera and iris in both modes (Supplementary S2). Following automatic localisation of the scleral spur (detailed below), the software classifies all corneoscleral pixels located peripheral to (i.e. in the direction away from the central cornea) a vertical reference line passing through the scleral spur as sclera. In ancillary mode, the software additionally segments the ciliary muscle using a few-shot approach (Supplementary S2)^26^ due to the lack of annotated data required for fully supervised learning. Because few-shot approaches generally produce less precise segmentation, downstream manual boundary refinement is required (thus making ancillary mode semi-automatic). Following segmentation, relevant anatomical boundaries are extracted as follows:

1. In primary mode, the software extracts the anterior and posterior boundaries of both the cornea and iris, followed by the detection of the anterior crystalline lens boundary using classical image processing techniques (Figure 3).
2. In ancillary mode, the software extracts: (1) the anterior and posterior ciliary muscle boundaries, extending horizontally from the scleral spur to the posterior tip (i.e. in the direction away from the anterior chamber) of the ciliary muscle mask; (2) the anterior scleral boundary spanning the same horizontal extent as the extracted ciliary muscle boundaries; and (3) the anterior iris boundary, extending horizontally from the scleral spur up to the image border.

**Figure 3.**
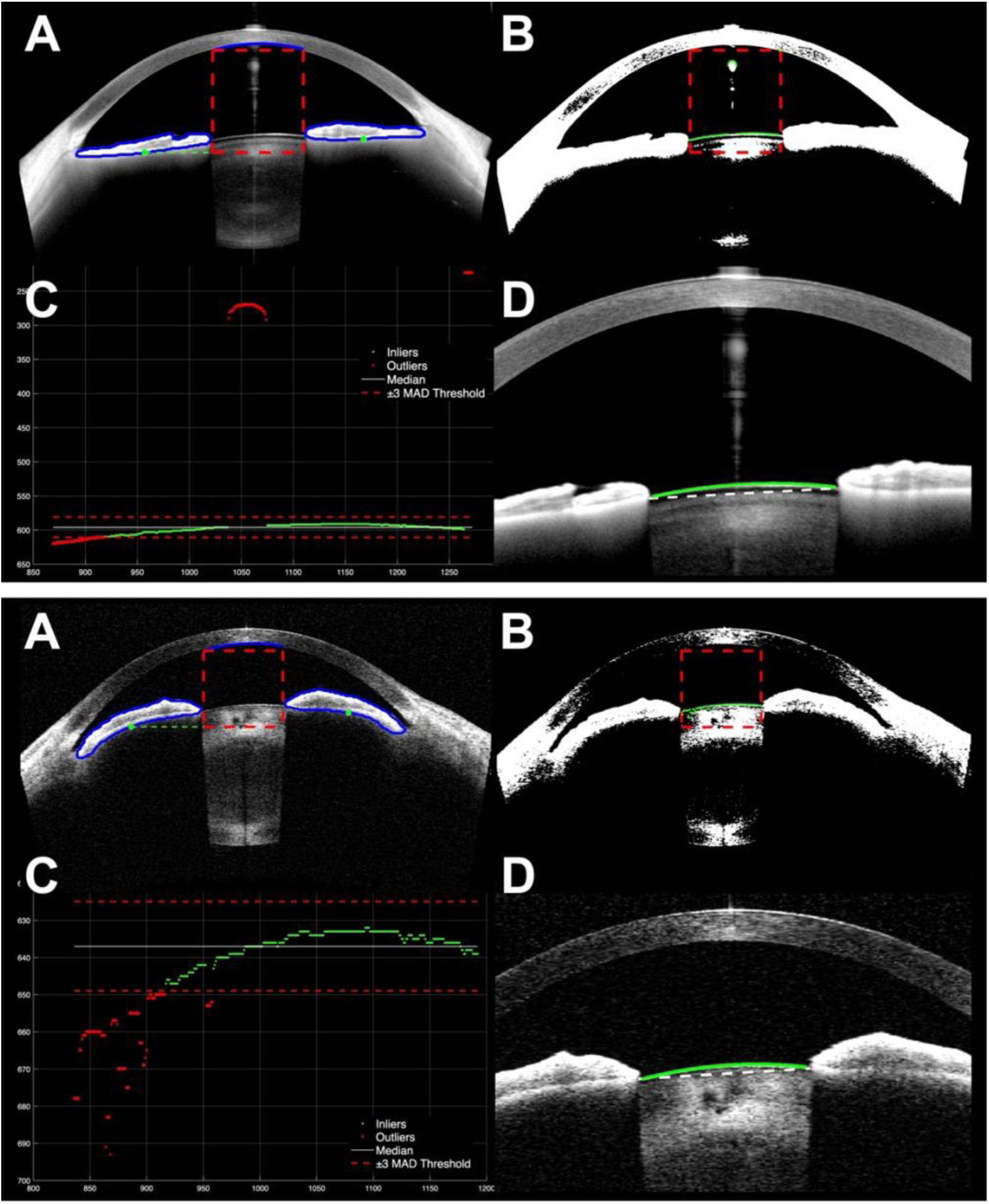
Image processing pipeline for detecting the anterior boundary of the crystalline lens, illustrated using examples with a wide (top panel) and a narrow (bottom panel; adapted from Zhao et al.^25^) iridocorneal angle. The software first defines a pupillary search region (dashed red box in A), bounded horizontally by the rightmost point of the left iris and the leftmost point of the right iris. The superior boundary of the search region is defined by the lowest point of the posterior corneal boundary within these horizontal limits, while its inferior boundary is defined by the lowest point of the posterior iris boundary between the horizontal midpoints of the two irises (green asterisks in A). Following median filtering and Otsu’s binarisation, the anterior-most foreground pixel in each image column is identified (green points in B). Outlying points (red crosses in C), defined as those with absolute vertical deviations exceeding three times the median absolute deviation (MAD), are excluded. The remaining inliers must span at least 50% of the pupil diameter (as defined in Table 2 and represented by the dashed white line in D) horizontally. If this criterion is satisfied, a second-order polynomial is fitted to the inliers and evaluated across the entire horizontal extent of the search region. Otherwise, the user is prompted to manually trace the boundary.

**Table 2.** Summary of software outputs. Note that distance refers to Euclidean distance.

| Feature | Mode | Definition |
|---|---|---|
| Corneal arc length | Primary | Anterior/posterior corneal arc length, calculated as the cumulative sum of distances between adjacent fitted points. |
| Central corneal thickness | Primary | Distance between the anterior and posterior corneal boundaries, measured perpendicularly from the anterior corneal boundary at the anterior corneal apex*. |
| Anterior chamber depth<sup>31</sup> | Primary | Perpendicular distance from the posterior corneal apex* to the anterior crystalline lens boundary. |
| Spur-to-spur distance<sup>16</sup> | Primary | Distance between the two scleral spurs. |
| Lens vault<sup>32</sup> | Primary | Perpendicular distance from the anterior pole of the crystalline lens (midpoint of its anterior arc length) to the straight line connecting the two scleral spurs. A positive value indicates a relatively posterior position of this line. |
| Pupil diameter<sup>16</sup> | Primary | Distance between the rightmost point of the left iris and leftmost point of the right iris (laterality refers to position within image). |
| Iris area | Primary | Total number of foreground pixels in the iris mask, scaled by pixel spacing metadata if available. |
| Iris curvature<sup>33</sup> | Primary | Maximum perpendicular distance from a straight line connecting the two endpoints of the posterior iris boundary. A positive value indicates anterior bowing (towards the cornea); the sign is determined based on the quadratic coefficient of a fitted second-degree polynomial. |
| Angle opening distance<sup>34</sup> | Both | Distance from a point on the posterior corneal boundary to the anterior iris boundary, measured perpendicularly to the posterior corneal boundary. By default, this posterior corneal point is located 0.5mm along the posterior corneal arc length (or 5% of the arc length if pixel spacing metadata are unavailable) from the scleral spur. This reference point can be adjusted using the “Angle reference” spinner in the GUI. |
| Trabecular-iris space area<sup>34</sup> | Both | Area bounded by: (1) posterior corneal boundary; (2) anterior iris boundary; (3) a perpendicular line from the scleral spur to the anterior iris boundary; and (4) angle opening distance line (defined above). Calculated as the total number of foreground pixels, scaled by pixel spacing metadata if available. |
| Ciliary muscle arc length<sup>19</sup> | Ancillary | Arc length of the anterior ciliary muscle boundary, calculated as the cumulative sum of distances between adjacent fitted points. |
| Ciliary muscle thickness<sup>19</sup> | Ancillary | Ciliary muscle thickness measured at 25%, 50% and 75% of its arc length (defined above), and at 1 mm arc length intervals from the scleral spur. Each thickness value represents the perpendicular distance from the anterior boundary of the ciliary muscle to its posterior boundary. |
| Scleral arc length^ | Ancillary | Arc length of the anterior scleral boundary, calculated as the cumulative sum of distances between adjacent fitted points. |
| Scleral thickness^ | Ancillary | Scleral thickness measured at 25%, 50% and 75% of its arc length (defined above), and at 1 mm arc length intervals from the scleral spur. Each thickness value represents the perpendicular distance from the anterior scleral boundary to the anterior ciliary muscle boundary. |

\*Corneal apex is defined as the point where the first derivative of the fitted second-degree polynomial (y = ax<sup>2</sup> + bx + c) equals zero: -b / (2\*a) = 0
^Strictly speaking, “sclera” as referred to herein includes the bulbar conjunctiva; because the scleral-conjunctival boundary is often not well demarcated, they are treated as a single entity

### Scleral Spur

The software employs a coarse-to-fine approach to scleral spur localisation, first estimating its approximate position (detailed in Figure 4) before feeding a 400 Χ 400-pixel crop centred on this initial estimate into a MobileNetV3-Large model for fine-grained localisation. We replaced the model’s final layer with a custom regression head comprising a 1280-to-512 fully connected layer, followed by a hard-swish activation function (output is 0 if X ≤ -3; X if X ≥ 3; otherwise, 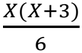, a 512-to-2 fully connected layer and a sigmoid activation function 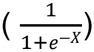. The model predicts the relative position of the scleral spur; that is, its x- and y-coordinates divided by image width and height, respectively. Training details are provided in Supplementary S2.

**Figure 4.**
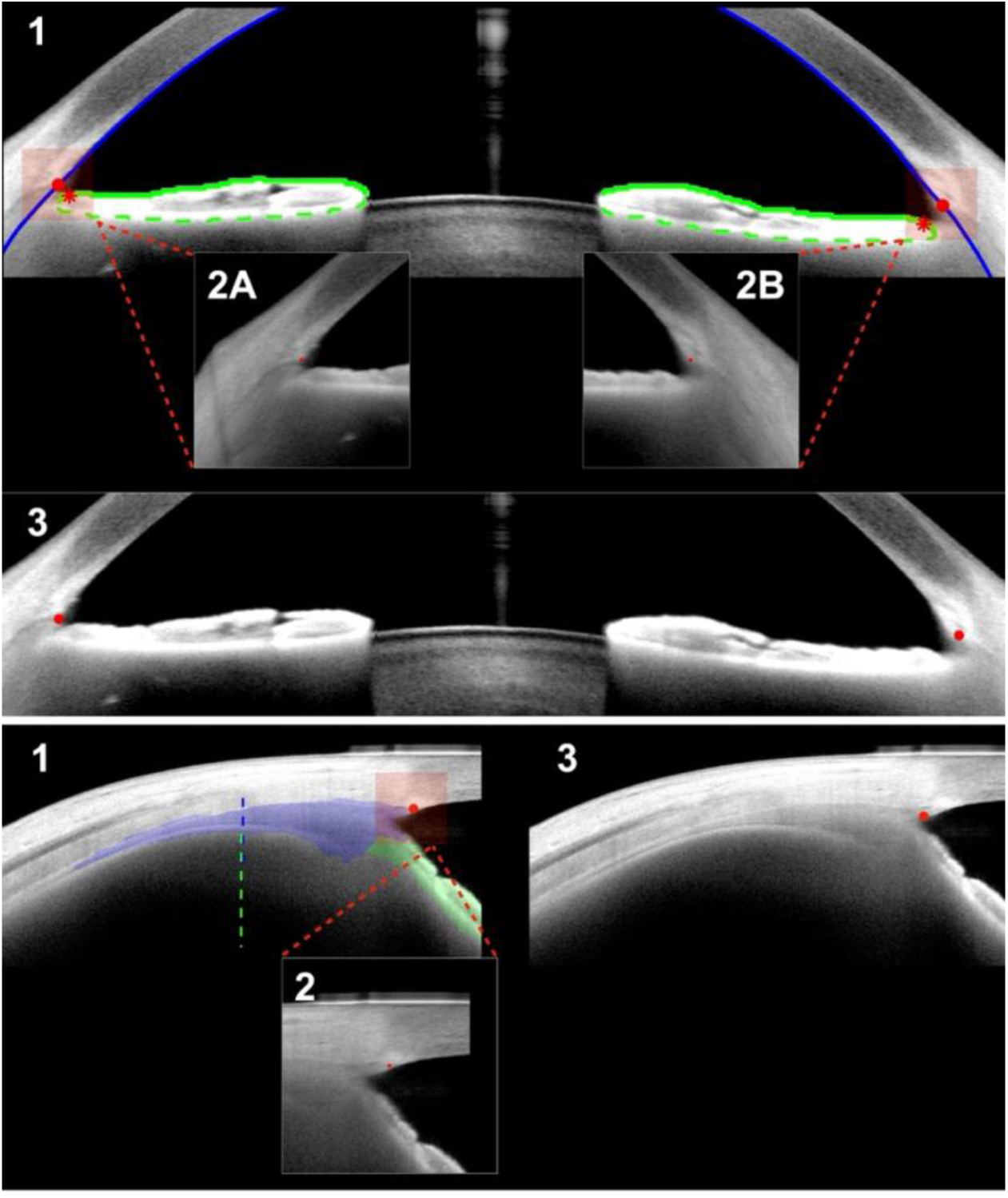
Scleral spur (SS) localisation in primary mode (top panel) and ancillary mode (bottom panel). Top panel (1): In primary mode, the initial SS position (red dot) is estimated as the point on the posterior corneoscleral boundary (blue curve) with the smallest Euclidean distance to each iris root (red asterisk). The left and right iris roots are defined at the 5 ^th^ and 95^th^ percentiles of the left and right anterior iris arc lengths (solid green outlines), respectively. Bottom panel (1): In ancillary mode, SS laterality is first determined by comparing the fraction of foreground pixels: (1) between the left and right halves of the predicted ciliary muscle mask (blue overlay), divided at its horizontal midpoint (dashed vertical blue line); and (2) in the iris mask (green overlay) across each half of the B-scan, divided at the horizontal midpoint of the B-scan (dashed vertical green line). Depending on the laterality, the initial SS position is estimated as the rightmost (right laterality) or leftmost (left laterality) point along the anterior boundary of the ciliary muscle. Both panels (2): A 400 Χ 400-pixel crop is then created, centred on the initial SS position. Both panels (3): Finally, a trained MobileNetV3-Large model refines the SS position (red dot) within the cropped region.

### Curve Fitting and Manual Refinement Tools

The software smooths each surface boundary by fitting a second-order polynomial (*y* = *ax*^2^ + *bx* + *c*). To account for its irregular shape, the iris is smoothed using piecewise second-order polynomials (Savitzky-Golay filter). In primary mode, the posterior corneal curve is constrained to pass through both the temporal (*x*_1_, *y*_1_) and nasal (*x*_2_, *y*_2_) scleral spur coordinates: 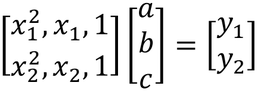. In ancillary mode, the anterior and posterior ciliary muscle curves are both constrained to pass through the posterior tip of the ciliary muscle mask, with the anterior curve additionally constrained to pass through the scleral spur.

Three GUI buttons allow the user to interactively refine the boundaries or scleral spur position when needed: (1) “Guide” pulls a boundary towards the desired position using mouse clicks; (2) “Drag” creates draggable waypoints along a boundary, and additional waypoints can be added to better delineate the boundary if needed; and (3) “Draw” allows the user to trace a boundary or mark the position of the scleral spur. To aid visualisation, image contrast is enhanced by clipping the top and bottom 1% of pixel intensities; that is, setting all values above the 99^th^ percentile to the 99^th^ percentile value and all values below the 1^st^ percentile to the 1^st^ percentile value.

### Refraction Correction

By default, the software does not perform refraction correction, as it assumes that such correction is applied internally by the imaging system (e.g. Heidelberg ANTERION Metrics App). When the user indicates that refraction correction is required (e.g. image acquisition using Heidelberg ANTERION Imaging App), the software uses a 2D raytracing algorithm based on Snell’s law^27,28^ in vector form as described previously.^29^ To illustrate, consider a ray *k* crossing the interface between medium *j-1* (e.g. air) and *j* (e.g. cornea), with the unit vector *k̂_j_*_−1_ indicating its incident direction. Following refraction at the point of incidence (*x_j_, y_j_*), the ray propagates through medium *j* in a direction given by the unit vector *k̂_j_*:

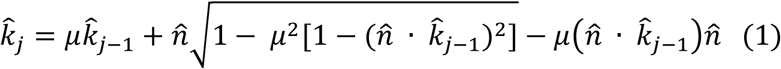

where *μ* represents the ratio of the refractive index of medium *j-1* to that of *J* (i.e. *n_j_*_−1_/*n_j_*), *n̂* · *k̂_j_*_−1_ represents the dot product between *n̂* · *k̂_j_*_−1_, and *n̂* represents the unit vector normal to the interface between medium *j-1* and *J* (e.g. anterior corneal boundary), which is in turn given by:

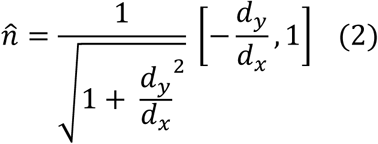

where 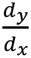 represents the slope of the tangent line to the interface at (*x_j_, y_j_*). The coordinates of the point (*x_j_*_+1_ *, y_j_*_+1_) at the subsequent interface, that is, between medium *j* and *J+1*, after propagating through medium *j* are:

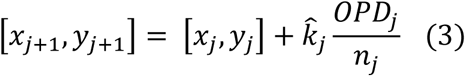

where *OPD_j_* is the optical path distance in medium *j* (calculated as |*y_j_*_−1_ − *y_j_*|). Equations 1-3 are iteratively applied across all interfaces, with the refracted ray at each interface serving as the incident ray for the next. The software defaults to refractive indices of 1.376 for the cornea,^30^ 1.3374 for the aqueous humour, ^30^ 1.41 for the sclera^19^ and 1.38 for the ciliary muscle.^19^ If the contact lens checkbox is selected, the software also accounts for its refractive index after tracing its anterior boundary (Supplementary S3), using a random refractive index of 1.37 as placeholder (since the actual value depends on the lens material). Supplementary Videos 1 and 2 show how the position of each boundary shifts as the refractive indices of relevant layers are reduced from their default values to 1 (i.e. no refraction correction) in primary and ancillary modes, respectively (for demonstration only).

### Software Summary

MOCHA is released under the GNU General Public License v3.0, which is a strong copyleft license guaranteeing the freedom to use, share and modify the software, provided that any modified versions are marked as changed and the source code is made openly available under the same license. A detailed description of the license is available at https://github.com/fyii200/MOCHA?tab=GPL-3.0-1-ov-file.

### Generated Outputs

MOCHA automatically creates an output directory (*MOCHAoutput/AS-primary* for primary mode or *MOCHAoutput/AS-CM* for ancillary mode) at the same level as the user-specified input directory, or at an alternative user-specified location. Within this directory, two subdirectories are created: *excel/* and *visualisations/*. In *excel/,* MOCHA saves an Excel spreadsheet (.xlsx) containing the extracted mode-specific features described in Table 2, alongside metadata such as the full input file path, crop option, image dimensions and scleral spur coordinates. Each time a new session is initialised (i.e. when MOCHA is launched), the software records a timestamp to name this file in the format [*yyyy-mm-dd_hh-mm*]*_results.xlsx*. MOCHA also generates the visualisation shown in Figure 5 to illustrate the extracted features, displaying it in the GUI and saving it in *visualiations/* using the naming format [*original file name*]*.jpg*.

**Figure 5.**
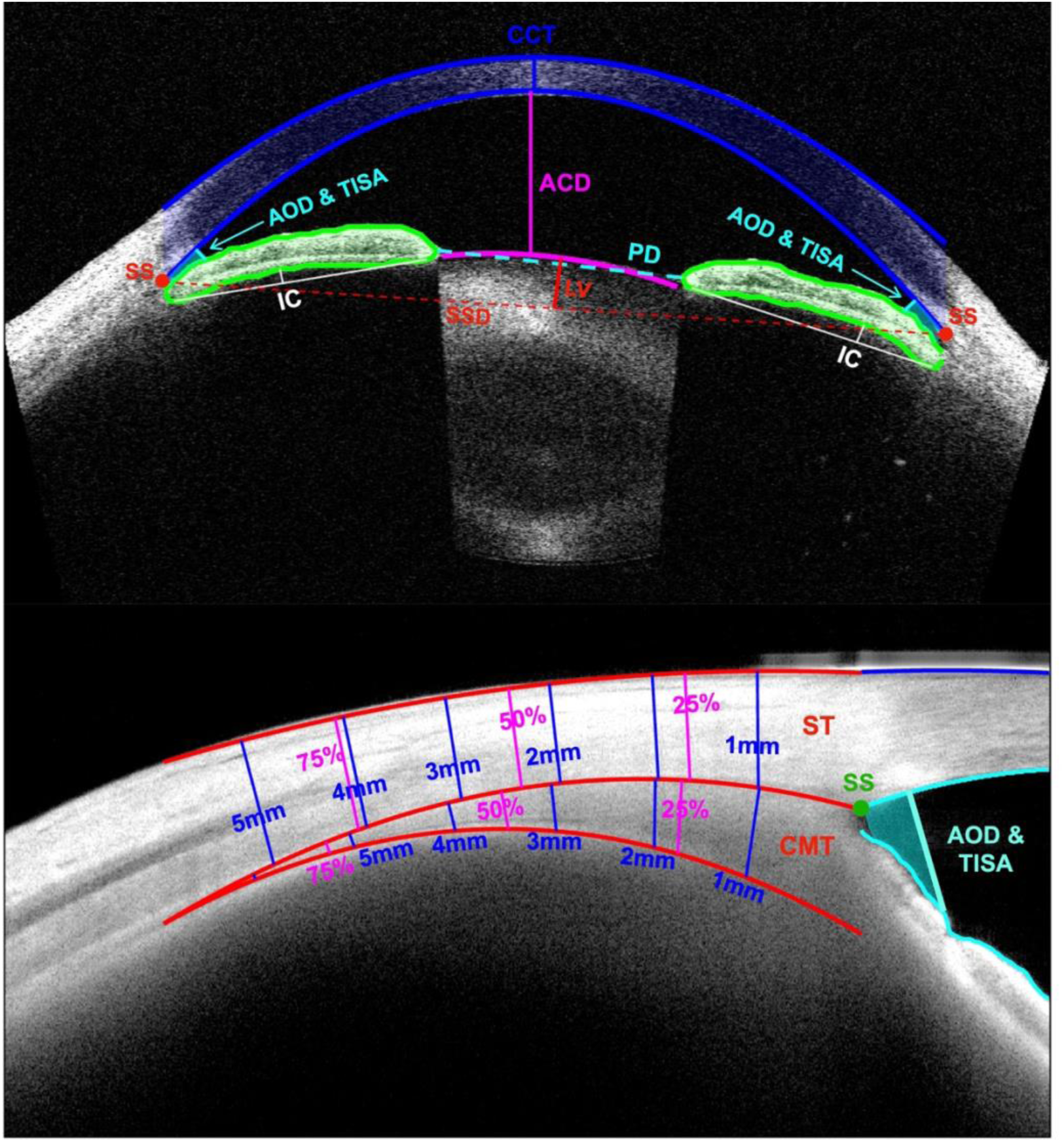
Surface boundaries and extracted features (as described in Table 2) in primary mode (top) and ancillary mode (bottom). ACD, anterior chamber depth; AOD, angle-opening distance; CCT, central corneal thickness; CMT, ciliary muscle thickness; IC, iris curvature; LV, lens vault; PD, pupil diameter; SS, scleral spur; SSD, spur-to-spur distance; ST, scleral thickness; TISA, trabecular-iris space area. The top image was adapted from Zhao et al.^25^

### Segmentation and Localisation Performance

We assessed ASnet’s segmentation performance using the Dice coefficient, calculated as (2 Χ |*P* ∩ *G*|) / (|*P*| + |*G*|), where *P* ∩ *G* represents the intersection between the predicted (|*P*|) and ground-truth (|*G*|) sets of foreground pixels. For corneoscleral segmentation, the mean (SD) Dice coefficient was 0.942 (0.034) in the AIDK test set, 0.965 (0.030) in the MCOA test set and 0.937 (0.018) in the META test set. The corresponding results for iris segmentation were 0.948 (0.013), 0.957 (0.031) and 0.900 (0.096), respectively. In the external MSDC dataset, the model yielded a mean (SD) Dice coefficient of 0.907 (0.037) for iris segmentation.

To assess the performance of scleral spur localisation, we calculated the Euclidean distance between the predicted and ground-truth coordinates, measured in pixels based on the original image dimensions. In the AGE test set (image dimensions: 2130 Χ 998 pixels), the localisation pipeline yielded a mean (SD) distance of 18.1 (15.2) pixels overall, with a mean (SD) of 17.6 (15.9) pixels in non-ACG cases and 20.0 (12.0) in ACG cases. The 10^th^, 25^th^, 50^th^, 75^th^ and 90^th^ percentiles were 6.5, 9.5, 14.5, 21.1 and 30.2 pixels, respectively. In the external MSDC dataset (image dimensions: 2035 Χ 1868 pixels), the mean (SD) Euclidean distance was 29.6 (22.1) pixels overall, with a mean (SD) of 27.0 (20.5) pixels in non-ACG cases and 37.3 (24.8) pixels in ACG cases. The corresponding 10^th^, 25^th^, 50^th^, 75^th^ and 90^th^ percentiles were 11.4, 16.3, 25.3, 38.1 and 51.4 pixels, respectively.

### Use Case Testing on External Data

We batch-processed the external MSDC dataset^25^ in primary mode (using default settings) to automatically extract features previously shown to be associated with ACG or a narrow gonioscopically determined angle. These included angle opening distance (AOD)^35,36^, trabecular-iris space area (TISA),^35,36^ anterior chamber depth (ACD),^35,37^ iris curvature,^33,35,37^ iris area^33,37^ and lens vault.^35,37^ Nasal and temporal iris curvature, iris area, AOD and TISA measurements were averaged (mean). Due to the absence of pixel spacing metadata, AOD and TISA measurements were obtained at a reference location corresponding to the fifth percentile of each B-scan’s posterior corneal arc length, as described in Table 2.

The boxplots in Figure 6 show the distribution of the derived features, stratified by ACG status and quintiles of posterior corneal arc length. As shown in the figure, ACG-positive B-scans exhibited lower AOD, TISA and ACD, together with greater iris curvature (increased anterior bowing of the iris towards the cornea), lens vault (more anteriorly positioned lens relative to the reference line connecting the scleral spurs) and iris area across all quintiles of posterior corneal arc length. These patterns were confirmed by logistic regression (Table 3), both with and without adjustment for posterior corneal arc length and/or scleral spur localisation error (where applicable).

**Figure 6.**
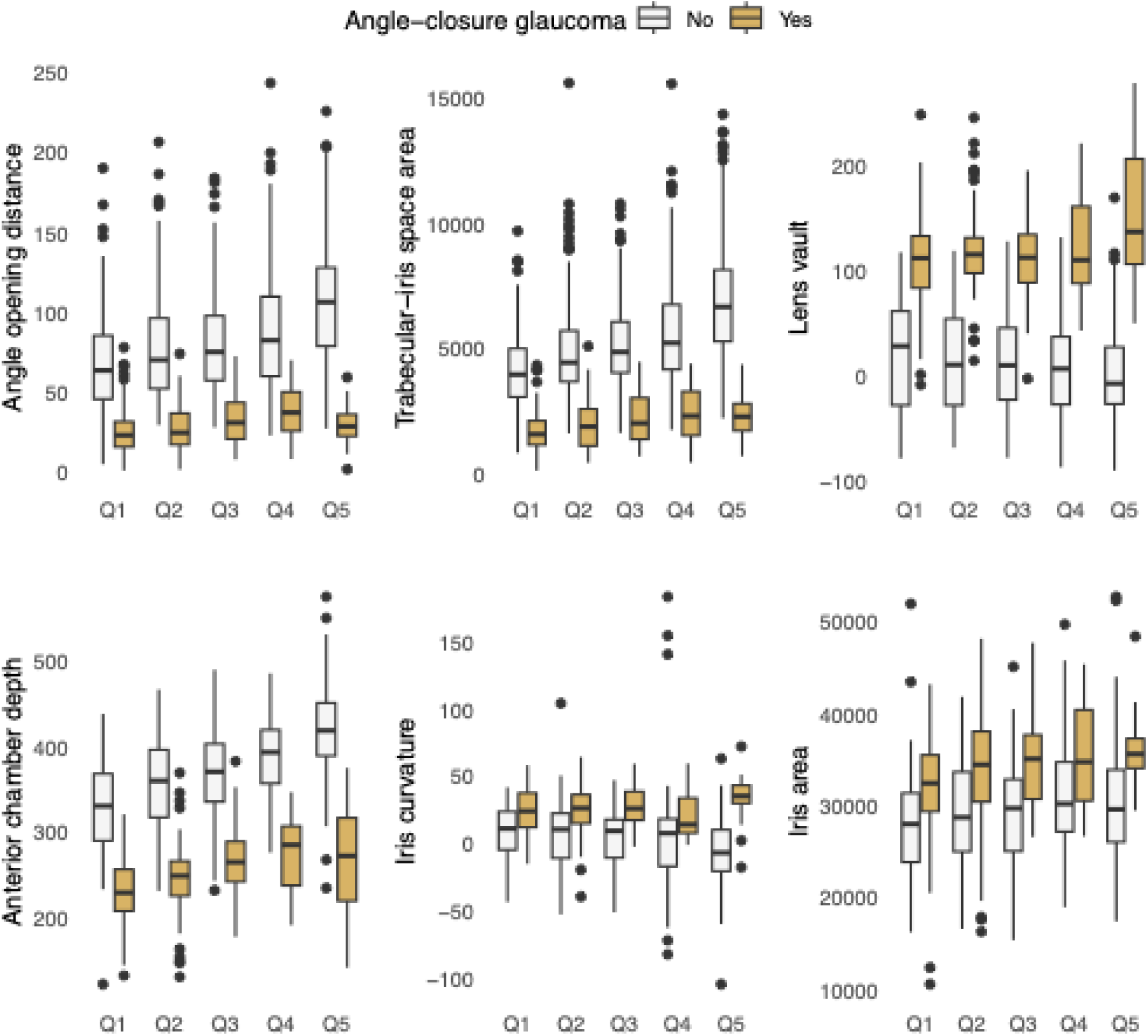
Distribution of pertinent MOCHA-extracted features in B-scans with and without angle-closure glaucoma, stratified by quintiles of posterior corneal arc length (Q1-Q5) in the unseen external dataset (MSDC). All features are expressed in pixels.

**Table 3.** Logistic regression with angle-closure glaucoma as the outcome (all P < 0.001).

| Feature | Univariable model | Multivariable model 1<sup>**A**</sup> | Multivariable model 2<sup>**B**</sup> |
|  | Odds ratio (95% CI) | Odds ratio (95% CI) | Odds ratio (95% CI) |
|---|---|---|---|
| Angle opening distance | 0.885 (0.869 to 0.899) | 0.886 (0.872 to 0.903) | 0.889 (0.873 to 0.903) |
| Trabecular-iris space area<sup>**C**</sup> | 0.005 (0.002 to 0.010) | 0.005 (0.002 to 0.011) | 0.005 (0.002 to 0.010) |
| Lens vault | 1.050 (1.044 to 1.057) | 1.050 (1.043 to 1.058) | 1.050 (1.043 to 1.058) |
| Anterior chamber depth | 0.952 (0.945 to 0.958) | 0.948 (0.941 to 0.955) | / |
| Iris curvature | 1.055 (1.046 to 1.065) | 1.051 (1.041 to 1.061) | / |
| Iris area<sup>**C**</sup> | 1.945 (1.675 to 2.271) | 2.416 (2.032 to 2.895) | / |

<sup>**A**</sup> Adjusted for posterior corneal arc length
<sup>**B**</sup> Adjusted for posterior corneal arc length and scleral spur localisation error (Euclidean distance from ground-truth coordinates), applicable only to features dependent on scleral spur position
<sup>**C**</sup> Unlike the other features (per 1 pixel increase), area-related features were modelled such that the OR estimates reflect a 1 standard deviation increase to ensure model stability

The area under the receiver operating characteristic curve (AUC-ROC) constructed from univariable logistic regression was around 95% for ACD, AOD, TISA and lens vault (Figure 7). While iris curvature (79.0%) and iris area (69.3%) had comparatively lower AUC-ROC, both remained well above the threshold for random classification.

**Figure 7.**
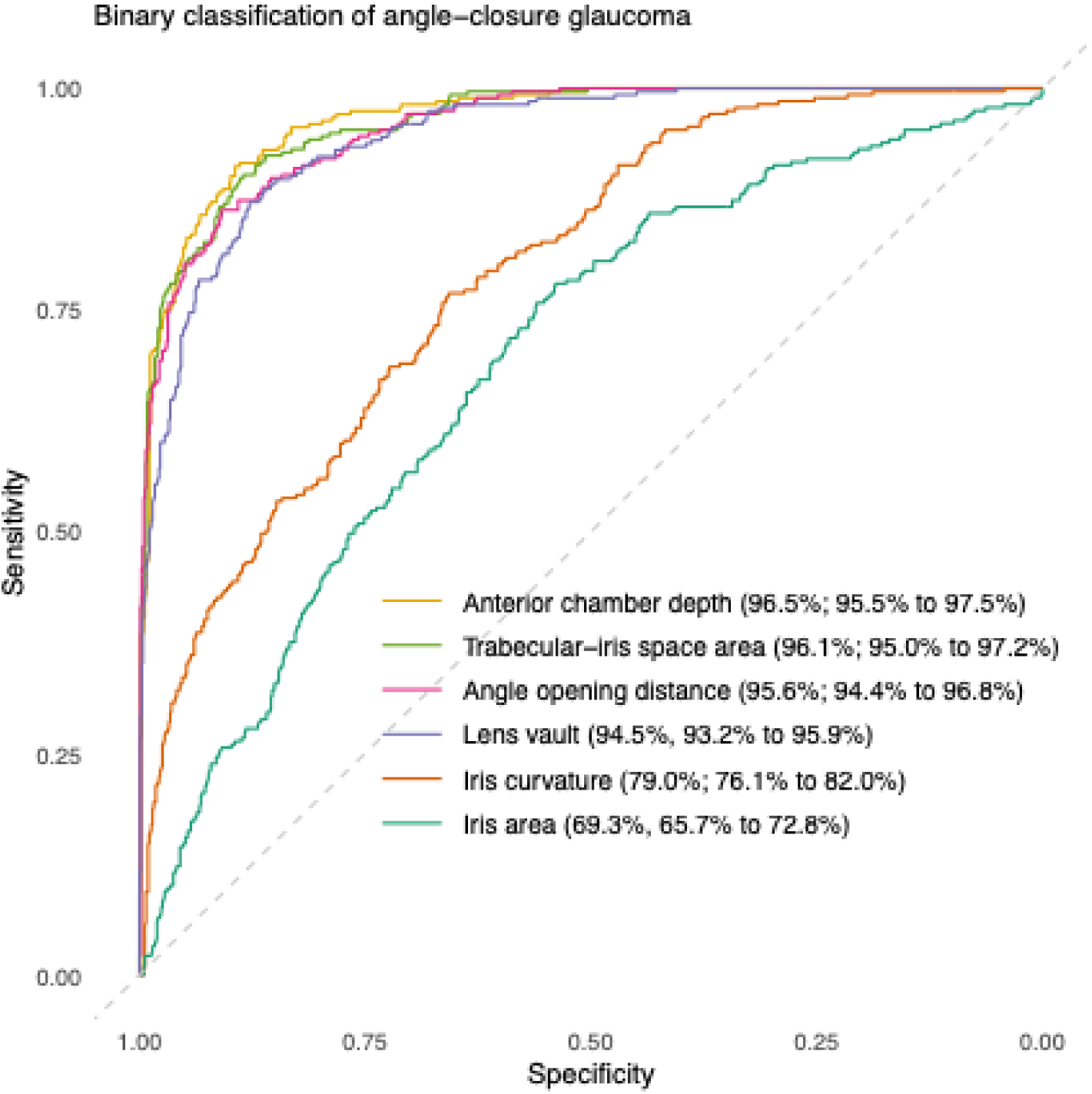
Receiver operating characteristic curves for angle-closure glaucoma detection using pertinent MOCHA-extracted features in the unseen external dataset (MSDC), with corresponding areas under the curve and 95% confidence intervals.

## Discussion

To our knowledge, MOCHA is the first open-source, standalone desktop application designed to extract a diverse range of quantitative features from AS-OCT scans, allowing manual boundary and landmark refinement as well as raytracing-based refraction correction when needed. Easily deployed via a single installer, the software can facilitate transparent, reproducible measurements across anterior segment studies and, as demonstrated herein, enable scalable retrospective analysis of AS-OCT datasets. Ongoing work has successfully applied MOCHA to investigate the association of refraction-corrected ciliary muscle morphology with myopia and relevant genetic variants.

The ASnet segmentation model integrated within MOCHA achieved high mean Dice coefficients of 0.937 to 0.956 for the corneosclera and 0.900 to 0.957 for the iris across the internal test sets. Even in the external MSDC dataset, the model achieved a Dice coefficient of 0.907 for iris segmentation, compared to the approximately 0.92 internal test performance achieved by the benchmark model trained directly on the same source dataset.^25^ For scleral spur localisation in the AGE test set, the mean Euclidean distance yielded by MOCHA’s pipeline (18.1 pixels) approaches the top test performances (9.4 to 14.9 pixels) reported in the AGE challenge,^24^ with the gap translating to ≤0.4% of the image width and ≤0.9% of the image height. When applied to the external MSDC dataset, its mean Euclidean distance of 29.6 pixels is comparable to the 22.5 pixels (internal test performance) reported for the benchmark model trained directly on the same source dataset,^25^ with the gap translating to ≤0.3% of the image width and ≤0.4% of the image height. Furthermore, the direction of association between the automatically extracted features and ACG in the external MSDC dataset was consistent with clinical expectations and previously reported findings.^33,35–37^ Along with AUC-ROC values well above random classification, these results support the reliability of MOCHA’s pipelines.

Despite the strengths highlighted above, MOCHA has several limitations. First, while GPU acceleration is available for DL-based operations, it is limited to NVIDIA GPUs with Compute Unified Device Architecture, per MATLAB R2026a computing requirements. Other GPUs, such as those on Apple Silicon (macOS), are not currently supported. That said, even without GPU acceleration, the processing time is reasonably short, as batch-processing the entire MSDC dataset took just over 20 minutes (approximately 1 second per B-scan) using a CPU and 36 GB of RAM. This efficiency is partly attributable to the use of relatively lightweight DL architectures (EfficientNet-B3 encoder and MobileNetV3-Large). Second, ancillary mode does not currently support fully automatic batch processing. Because this mode relies on few-shot segmentation to generate an initial outline of the ciliary muscle, manual boundary refinement is required downstream, as noted earlier. Third, although it is well established in the literature that corneal surface boundaries are approximately parabolic,^38–41^ this assumption may not hold in all cases, particularly in the presence of corneal ectasia (e.g. keratoconus). Fourth, MOCHA does not support 3D reconstruction or analysis of AS-OCT data, and thus pertinent volumetric features such as iris volume are not natively computed by the software. A related limitation is that the raytracing-based refraction correction algorithm^29^ operates in 2D rather than 3D space. While computationally efficient, this approach makes simplified assumptions about ocular geometry (e.g. the anterior eye is rotationally symmetrical).^42^

As most features computed in primary mode pertain to the anterior chamber and iridocorneal angle, a future direction is to expand cornea-specific measurements beyond thickness and arc length. For example, topographical mapping of the anterior and posterior corneal curvature from the centre towards the periphery could prove useful in keratoconus management.^43^ Additional modules planned for future releases of MOCHA include, but are not limited to: (1) detecting potential corneal lesions and, when present, localising (e.g. within or beyond the central 3 mm zone) as well as segmenting the affected regions; (2) image quality assessment; and (3) segmenting the crystalline lens to extract features such as lens thickness and tilt.

In summary, existing tools for quantitative AS-OCT analysis are proprietary, lack support for end-to-end processing (e.g. requiring manual scleral spur localisation or offline refraction correction when necessary) or focus exclusively on a single structure (ciliary muscle). MOCHA addresses these limitations. In the long term, MOCHA is envisioned as an open-source software suite offering user-friendly, GUI-based tools for analysing ophthalmic imaging data beyond AS-OCT.

## Data Availability

No data were generated in the present study

https://github.com/fyii200/MOCHA

## Software repository

The source code and installers are hosted on GitHub (https://github.com/fyii200/MOCHA). The repository provides documentation on license, software usage, workflow examples, GUI elements, input file formats, generated outputs, contact information for support and software updates.

## Acknowledgements

The authors would like to acknowledge Dr Andrew Carkeet of Queensland University of Technology for constructing the Badal optometer that provided a visual target for the acquisition of AS-OCT B-scans that were used for the few-shot ciliary muscle segmentation mentioned in the main text and described in Supplementary S2. FY acknowledges funding support from City University of Hong Kong (Dongguan) in the form of a research start-up fund (R002026G0250). JL was supported by the QUT Postgraduate Research Award Stipend and Higher Degree Research Tuition Fee Sponsorship administered by Queensland University of Technology. The funders were not involved in the study design, software development, data analysis, writing of the report and decision to submit the article for publication, and the authors declare no relevant competing interests.

