## Supplementary S1, Supplementary S2, Supplementary S3 for "MOCHA: open-source software for quantitative analysis of anterior segment optical coherence tomography"

A total of 4089 B-scans from three publicly available datasets (AIDK, MCOA and META) were used to develop ASnet.

1. **AIDK:** This dataset comprises 1168 B-scans from 64 individuals (44 males) aged 4-92 years with keratitis, acquired using a swept-source OCT device (Tomey Corporation, Nagoya, Japan). Ground-truth corneoscleral and iris masks were available for 768 B-scans from six individuals. For the remaining 58 individuals (400 B-scans), only corneoscleral ground-truth masks were available. To complete the dataset, one author (FY) manually segmented the iris across all 400 B-scans using MATLAB’s Image Segmenter app (see A in the figure below for an example). To assess inter-annotator agreement, another author (JL) independently segmented one randomly selected B-scan per individual (see B in the figure below, which shows the same B-scan as A). Comparison of the iris masks from both annotators yielded a mean ± SD Dice coefficient of 0.91 ± 0.03.

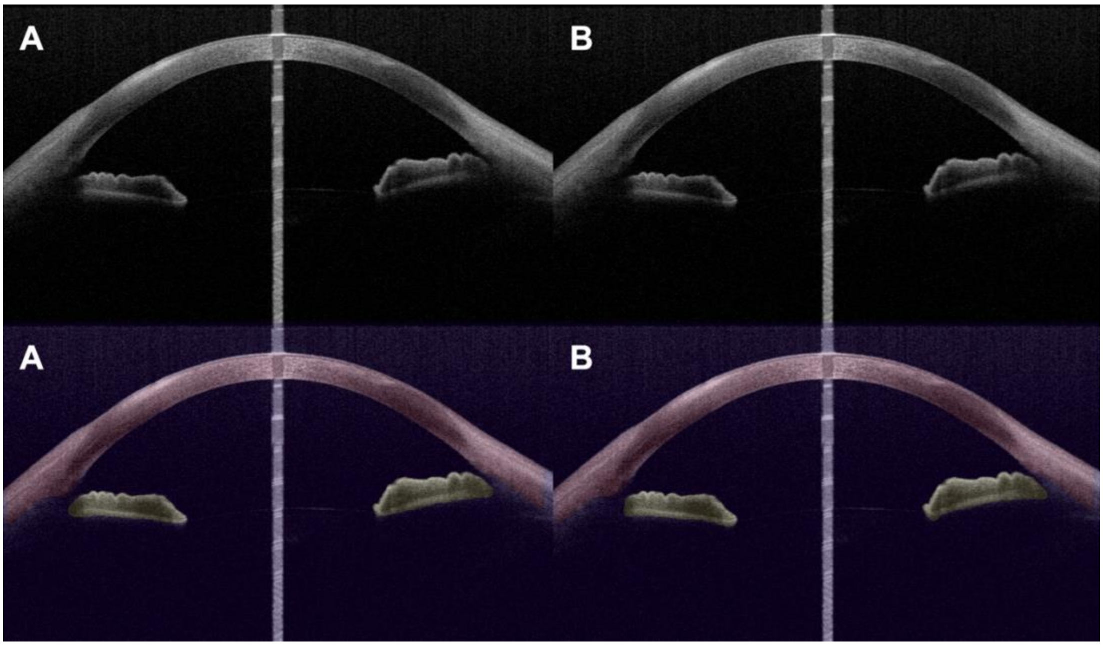


- Images were adapted from the following sources under the CC BY 4.0 license (https://creativecommons.org/licenses/by/4.0/).
  1. Sun Y, Maimaiti N, Xu P, Jin P, Cai J, Qian G, et al. An AS-OCT image dataset for deep learning-enabled segmentation and 3D reconstruction for keratitis. Sci Data. 2024;11:627.

2. Ye, Juan (2024). AIDK: An AS-OCT image dataset for deep learning-enabled segmentation and 3D reconstruction for keratitis. figshare. Collection. https://doi.org/10.6084/m9.figshare.c.7036994.v1


2. **MCOA:** This dataset comprises 6272 B-scans from 300 individuals aged 3-90 years (163 males), including 131 with normal corneas and 169 with corneal opacity, acquired using a swept-source OCT device (TowardPi Medical Technology, Beijing, China). In the original dataset, corneal ground-truth masks were only available for eyes with corneal opacity, while iris ground-truth masks were entirely unavailable. We randomly sampled one B-scan per imaged eye from these 300 individuals, yielding 392 B-scans (205 normal and 187 with corneal opacity); only this subset was used in the present study. One author (FY) segmented the iris across all 392 B-scans and the corneosclera in the 205 normal B-scans (see A in the figure below for an example). To assess inter-annotator agreement, another author (JL) independently segmented a random subset of these B-scans: iris in 200 B-scans (100 normal and 100 with corneal opacity) and corneosclera in 100 normal B-scans (see B in the figure below, which shows the same B-scan as A). The mean ± SD Dice coefficient was 0.98 ± 0.01 for corneoscleral segmentation and 0.87 ± 0.06 for iris segmentation.

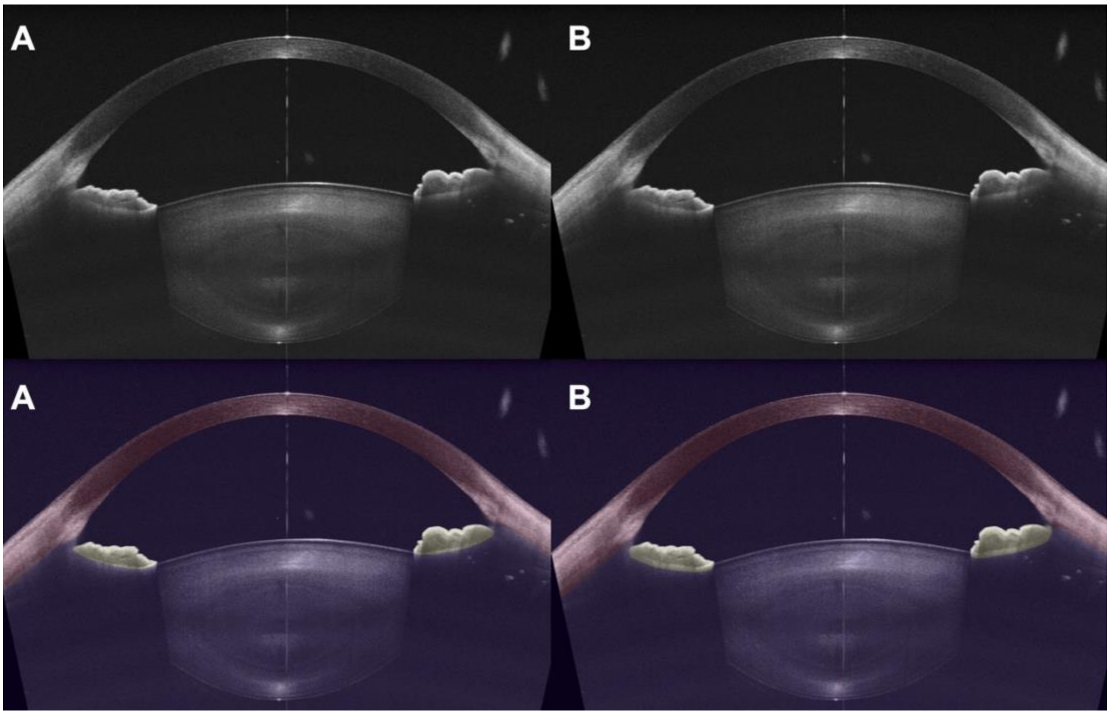

- Images were adapted from the following sources under the CC BY 4.0 license (https://creativecommons.org/licenses/by/4.0/).
  1. Ma X, Fang J, Wang Y, Hu Z, Xu Z, Zhu S, et al. MCOA: A Comprehensive Multimodal Dataset for Advancing Deep Learning in Corneal Opacity Assessment. Sci Data. 2025;12:911.
  2. Xu, Wen; Ma, Xinyu (2025). MCOA: A Comprehensive Multimodal Dataset for Advancing Deep Learning in Corneal Opacity Assessment. figshare. Dataset. https://doi.org/10.6084/m9.figshare.28123088.v1

3. **META:** This dataset, provided by Reality Labs (Meta), comprises multiple processed volumes of whole-eye OCT scans acquired from 34 individuals using a custom, spectrally multiplexed swept-source OCT system. These individuals were not reportedly recruited from a clinical setting and may thus be presumed to be mostly free of significant ocular conditions. We extracted one anterior-segment volume per individual, yielding a total of 2529 B-scans. Ground-truth corneoscleral and iris masks were available for all scans. Due to license requirements (XRCIA Noncommercial Research License Agreement), we are unable to “reproduce, disclose, make available…the Licensed Content to any third party” and have therefore not shown examples from this dataset. Data access request can be made at: https://www.meta.com/emerging-tech/eye-tracking/rloct/?srsltid=AY6E96171ssJMTHwvX0AHRrVDk-lHlqMU3QW3M198he9khxKR2-rXMSr

- Qian R, Fromm C, Anand P, Johnson K, Willms Z, Ding Y, et al. Open-source segmentation and biometry dataset using spectrally-multiplexed whole-eye optical coherence tomography. arXiv e-prints. 2026:arXiv:2605.19191.

### Supplementary S2

#### Corneoscleral and iris segmentation

ASnet was trained for 50 epochs with a batch size of 16, using the Adam optimiser and a cosine annealing scheduler (initial learning rate of $1 \times 10^{-3}$). The loss function summed Dice loss and class-weighted cross entropy loss, where the weight for each class was calculated as the square root of the mean foreground-to-background pixel ratio. To ensure equal representation of each individual regardless of B-scan count, weighted random sampling was applied during training, with the sampling weight assigned for each B-scan being the inverse of the total number of B-scans belonging to that individual in the training set.

Training data were augmented on the fly through a combination of random operations, each applied with a 50% probability: (1) affine transformations (rotation between -45° and +45°, vertical translation up to 20% of image height, scaling from 50% to 150% of original image size and shearing along the x-axis from -30° to 30°); (2) lateral (left/right) cropping to simulate ciliary muscle scans expected in ancillary mode; (3) gamma noise addition; and (4) horizontal flip. The model weights from the epoch that yielded the lowest validation loss (epoch 42) were selected as the final model weights. The aggregate and dataset-specific loss curves are shown in the figure below.

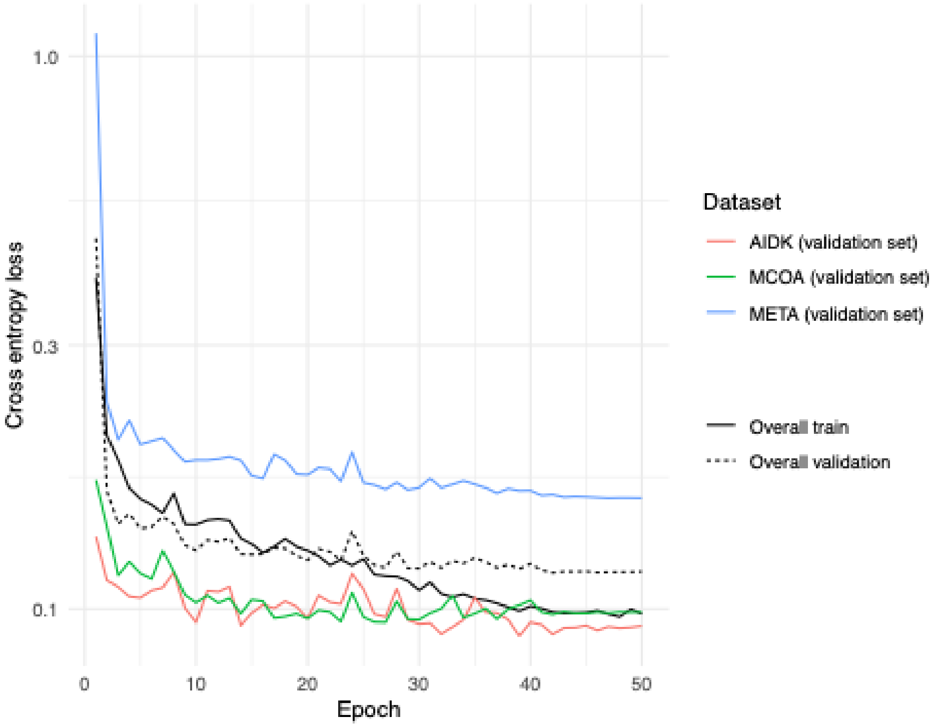

### Ciliary muscle segmentation

The software performs ciliary muscle segmentation to generate an initial outline of the structure using a few-shot semantic segmentation approach (prototype mixture models) described by Yang et al. (2020). The support set created for this task comprised four ciliary muscle B-scans from one of the authors (JL), acquired using the ANTERION AS-OCT (Heidelberg Engineering, Heidelberg, Germany) under two accommodation conditions: zero and five dioptres (two B-scans each). Ground-truth masks were generated by an annotator (FY) using the Image Segmenter App in MATLAB (shown in the Figure below).

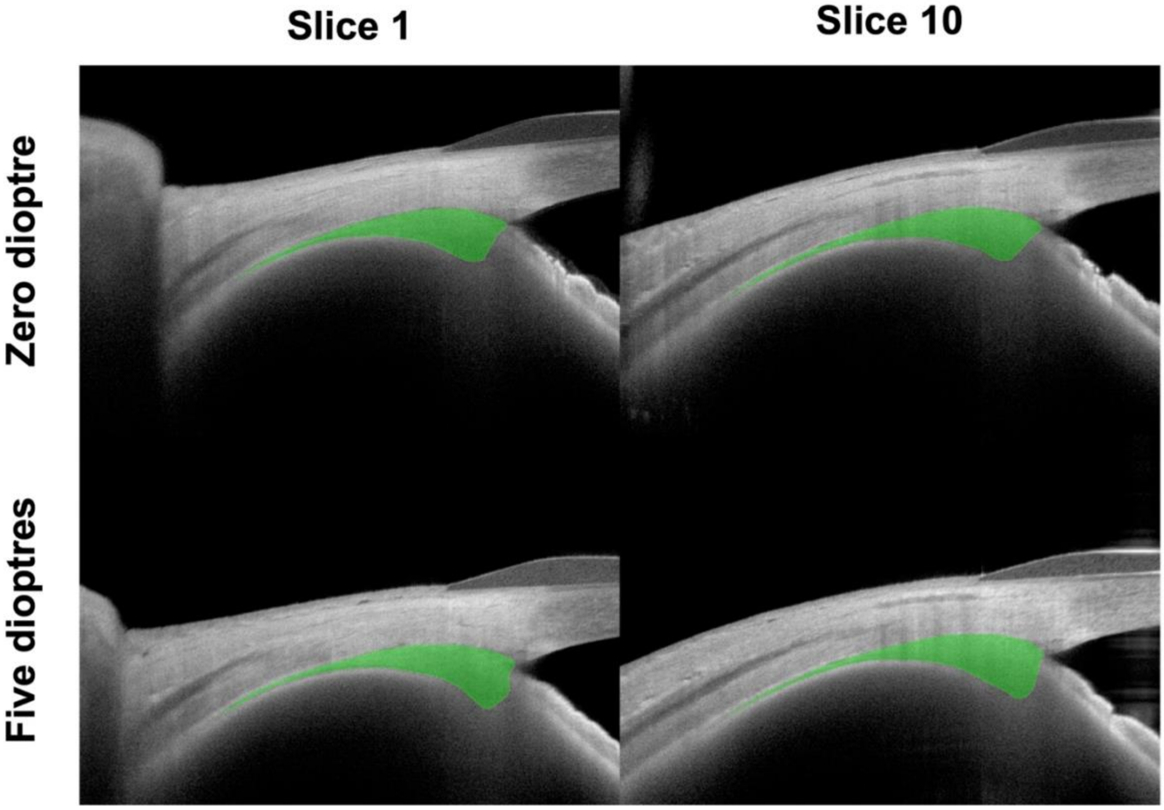


The software also includes a “fine-tune” button (red dashed box in the top left corner of the figure below), allowing users to add their own support images and create the corresponding ground-truth masks.

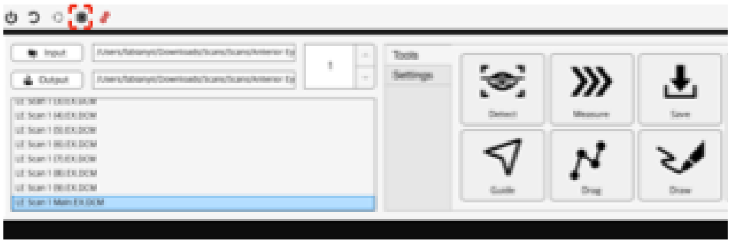

We used ASnet’s second to fifth encoder stages, with trained weights from the corneoscleral and iris segmentation task, to extract features from each support image (resized to ASnet’s expected input dimensions of 256 X 256 pixels). As detailed in the table below, the resulting feature maps were processed as follows:

1. Feature maps from the third to fifth encoder stages were resized to match the resolution of the feature map from the second encoder stage (height [H] = width [W] = 128 pixels).
2. All four feature maps (one from each encoder stage) were concatenated along the channel (C) dimension.
3. The concatenated feature map was flattened to [H*W, C] and multiplied by the correspondingly resized + flattened ground-truth ciliary muscle mask (and its inverse, 1 - mask) to isolate foreground (ciliary muscle) and background feature representations.
4. The flattened array (feature representations) pertaining to each of the four support images were stacked [4*H*W, C].
5. The feature representations were grouped into six clusters (“prototypes”) per class (foreground and background) using the expectation-maximisation (EM) algorithm.

| Processing step | Dimensions | $2^{nd}$ encoder stage | $3^{rd}$ encoder stage | $4^{th}$ encoder stage | $5^{th}$ encoder stage |
| --- | --- | --- | --- | --- | --- |
| Original feature maps | [H, W, C] | [128, 128, 40] | [64, 64, 32] | [32, 32, 48] | [16, 16, 136] |
| Resized | [H, W, C] | [128, 128, 40] | [128, 128, 32] | [128, 128, 48] | [128, 128, 136] |
| Concatenated | [H, W, C] | [128, 128, 256] | | | |
| Flattened | [H*W, C] | Foreground: [16384, 256]<br>Background: [16384, 256] | | | |
| Stacked | [H*W, C] | Foreground: [65536, 256]<br>Background: [65536, 256] | | | |
| Prototypes following EM | [6 clusters, C] | Foreground: [6, 256]<br>Background: [6, 256] | | | |

At inference, the software applies the same feature extraction procedure to the input (query) B-scan. The resulting feature representations are compared against the classspecific prototypes (from above) using cosine similarity, and a softmax function converts the similarity scores into probabilities. The probabilities corresponding to the ciliary muscle prototypes are summed to produce a foreground probability map, which is upsampled to the original image dimensions. Finally, the probability map is binarised using a threshold of 0.5; this threshold can be adjusted via a numeric slider in the GUI (indicated by the red arrow below).

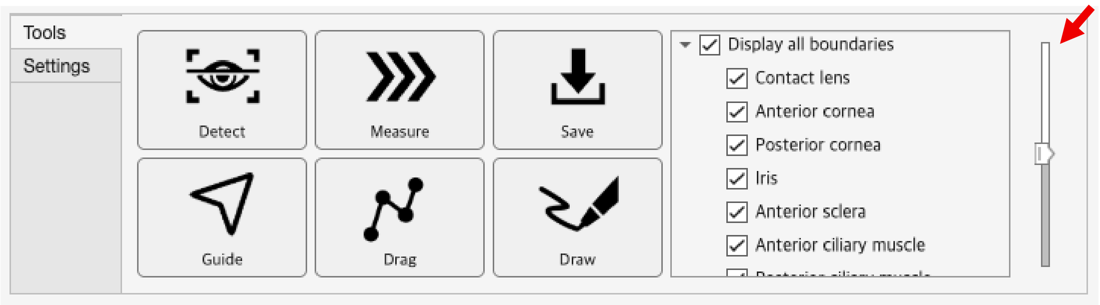


The figure below shows the segmentation generated using different threshold values, along with the fitted second-degree polynomial curves described under “Curve Fitting and Manual Refinement Tools“ in the main text. The green dot indicates the scleral spur, which is automatically localised as described under “Scleral Spur” in the main text. The position of the fitted curves can be further adjusted using the “Guide”, “Drag” and “Draw” buttons shown in the figure above.

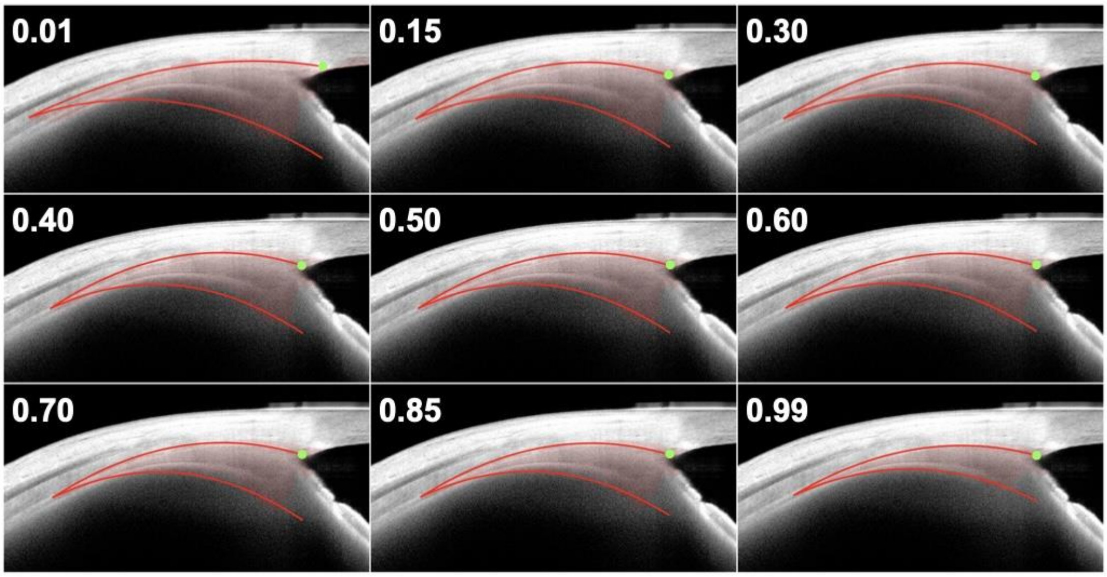



- Yang B, Liu C, Li B, Jiao J, Ye Q. Prototype Mixture Models for Few-Shot Semantic Segmentation. In: Vedaldi A, Bischof H, Brox T, Frahm J-M, editors. Computer Vision – ECCV 2020. Cham: Springer International Publishing; 2020. p. 763-78.

#### Scleral spur localisation

The MobileNetV3-Large model used for scleral spur localisation was trained for 50 epochs with a batch size of 16, using the Adam optimiser alongside a cosine annealing scheduler (initial learning rate: $1 \times 10^{-3}$). Mean squared error (MSE) was used as the loss function, with instances lacking a visible scleral spur (e.g. as a result of random data augmentation) excluded from the loss calculation. Data augmentation included random affine transformations (rotation between -45° and +45° and horizontal/vertical translation up to 20% of image width/height) and gamma noise, each applied with a 50% probability.

During training, the 400 X 400-pixel input crop was centred on the ground-truth scleral spur coordinates, with random offsets of up to 50 pixels applied independently in the horizontal and vertical directions to simulate errors in the initial coordinate estimates. During validation and internal/external testing, the crop was instead centred on the initial estimates obtained using information from the surrounding anatomical structures as detailed in Figure 4 of the main text. The model weights from epoch 30, which yielded the lowest validation loss (loss curves are displayed in the figure below), were selected as the final model weights.

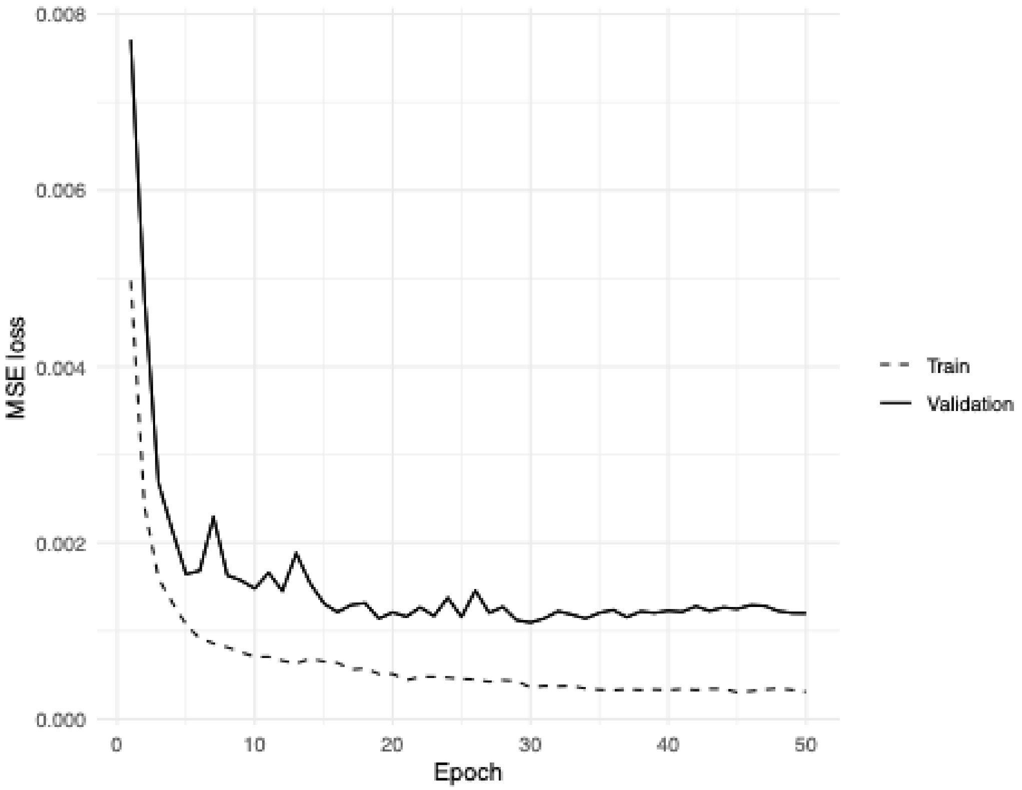

### Supplementary S3

If the “contact lens” checkbox is selected in the GUI, the software estimates the lens position by performing a column-wise search to identify the anterior-most foreground pixels following median filtering and Otsu’s binarisation. Because the bulk of a contact lens rests on the anterior corneal surface, the search region is confined to the horizontal extent of the cornea. Detected points falling within the top or bottom 10% of vertical distances from the anterior corneal surface are treated as low-confidence detections and discarded. A second-degree polynomial is then fitted to the remaining points and evaluated across the original search region. If accounting for the refractive index of the contact lens beyond the cornea is desired (e.g. when measuring ciliary muscle thickness in ancillary mode), the “Drag” button described in the main text (and illustrated in the figure below) can be used to manually extend the lens boundary.

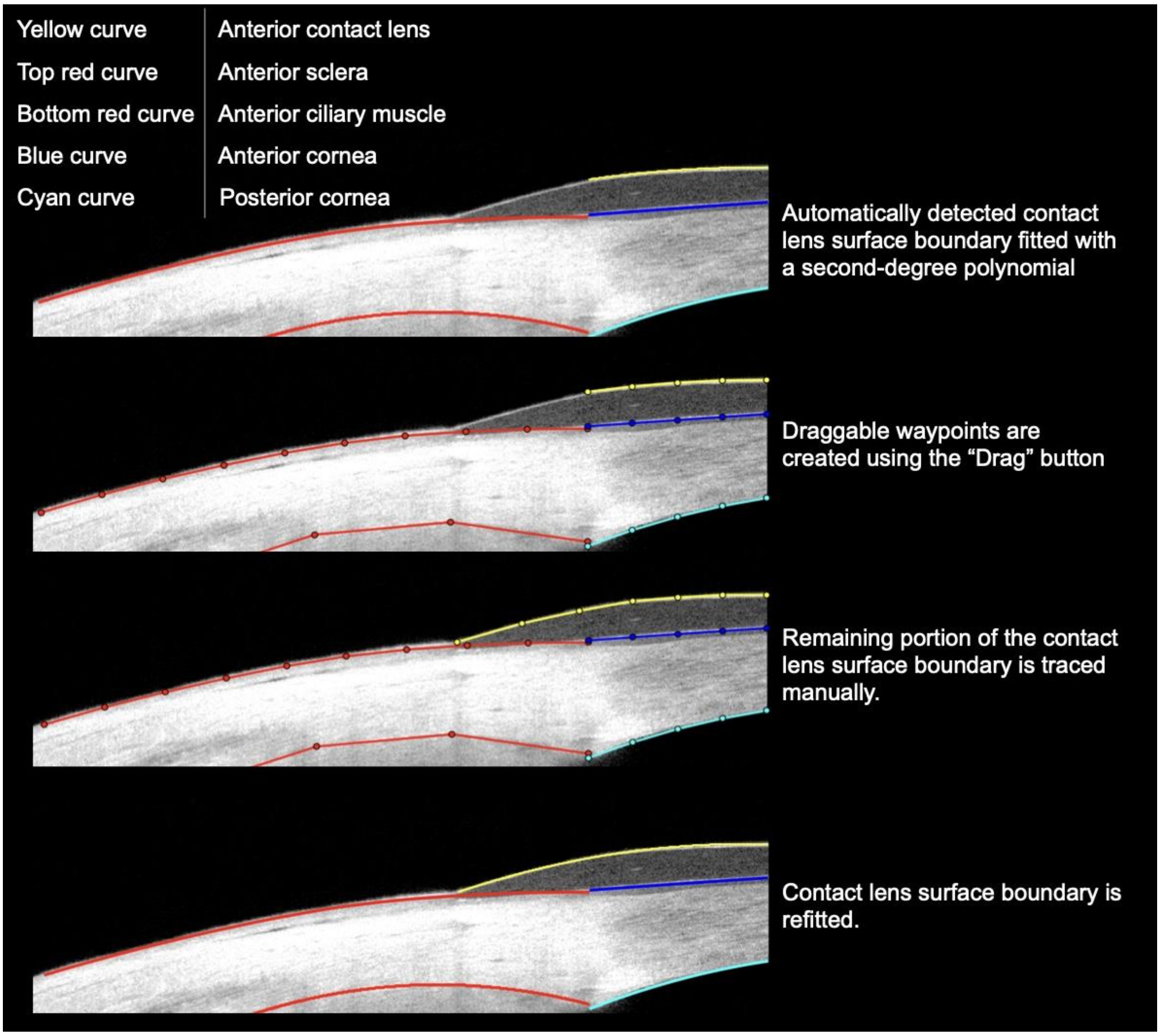
